# A Multimodal Analysis of Endogenous Ethanol in Human Portal Venous Blood

**DOI:** 10.64898/2026.12.21.26370916

**Authors:** Brooke A Rice, Raquel Benedé-Ubieto, Emma Butler, Cheryl Reed, Jay Luther, Esperance Schaefer, Wei Zhang, Thomas J. Wang, Courtney Panciotti, Peter Konyn, William Brugge, Tamara J. Phillips, Marvin Ryou, Russell P. Goodman

**Affiliations:** Division of Gastroenterology, Department of Medicine, Massachusetts General Brigham, Boston, MA, USA; Endocrine Unit, Division of Endocrinology, Department of Medicine, Massachusetts General Brigham, Boston, MA, USA; Department of Behavioral Neuroscience, Oregon Health & Science University, Portland, OR, USA; Division of Gastrointestinal and Liver Diseases, Keck School of Medicine of USC, Los Angeles, CA, USA; Children’s Hospital Boston, Boston, MA, USA; VA Portland Health Care System, Portland, OR, USA

**Keywords:** Endogenous ethanol production, portal venous blood, alcohol dehydrogenase, gas chromatography, metabolic dysfunction-associated steatotic liver disease (MASLD)

## Abstract

**Background & Aims:** While certain microorganisms isolated from the human gut are capable of generating ethanol under appropriate culture conditions, the prevalence, magnitude, and pathophysiologic importance of microbiome-derived endogenous ethanol production (EEP) in humans remains controversial. Portal venous sampling provides the most direct assessment of EEP, which can be quantified using different methods. We sought to compare three different assays - a commercially available enzymatic assay kit, gold-standard gas chromatography mass spectrometry (HS-GC-MS), and gas chromatography flame ionization detection (GC-FID) - in an outpatient cohort undergoing endoscopic ultrasound (EUS)-guided portal venous blood sampling.

**Methods:** We analyzed 67 portal venous blood samples collected during EUS. Ethanol was measured in parallel using a commercial ADH-based fluorometric enzymatic assay and HS-GC-MS, with GC-FID performed in a subset of samples. Enzymatic assay stability was assessed through four freeze-thaw cycles over eight months.

**Results:** Enzyme-based assays detected millimolar ethanol-equivalent signal in portal venous blood across all patients. The enzymatic assay signal remained stable across repeated freeze-thaw cycles. In contrast, ethanol was not detected above the limit of detection by HS-GC-MS, and only a single GC-FID sample generated a signal below the quantifiable range.

**Conclusions:** We report a systematic discordance between ADH-based enzymatic and chromatographic measurements of portal venous ethanol, with ADH-based enzymatic assays reporting higher apparent ethanol concentrations that were not corroborated by more analytically specific chromatographic methods. We propose that this discordance may reflect cross-reactivity of non-ethanol ADH substrates in enzymatic assays. Accordingly, we suggest that future studies of EEP should report chromatographic ethanol quantification alongside enzymatic measurements. Our study does not exclude the possibility that endogenous ethanol exists below the detection limits of chromatographic methods, nor does it establish the prevalence or biological relevance of endogenous ethanol production.

---

Certain microorganisms isolated from the human gut are capable of generating ethanol under appropriate culture conditions^1,2^. In rare but well-documented cases of “auto-brewery syndrome,” intestinal microbes produce intoxicating ethanol concentrations after carbohydrate ingestion, providing clinical evidence that the gut can in certain cases function as an endogenous ethanol source^2^. Beyond these rare cases, endogenous ethanol production (EEP) has been proposed as a contributor to metabolic dysfunction-associated steatotic liver disease (MASLD) based on reports of millimolar ethanol concentration in portal venous blood from patients with fatty liver disease, with the highest level in those with steatohepatitis^3,4.^ Despite these reports, the prevalence, magnitude, and pathophysiologic importance of microbiome-derived endogenous ethanol production in humans remain controversial.

Rigorous assessment of EEP requires accurate measurement of ethanol in portal venous blood, as hepatic first-pass metabolism could in principle entirely mask microbiome-generated ethanol before it reaches the peripheral circulation. A potential limitation of enzyme-based ethanol assays that have previously been used to measure EEP^4^ is that alcohol dehydrogenases (ADH) are promiscuous enzymes with multiple documented substrates, including alcohols other than ethanol^5,6^. An enzymatic signal in complex biologic fluids such as portal blood could therefore reflect oxidation of other substrates and be misattributed to ethanol.

We therefore sought to directly assess the prevalence of EEP in a cohort of patients by comparing three different methods of measuring ethanol in portal veinous blood: an ADH-based enzymatic assay, headspace gas chromatography-mass spectrometry (HS-GC-MS), the gold standard for forensic measurement of ethanol, and gas chromatography-flame ionization detection (GC-FID). We analyzed 67 samples from patients undergoing clinically indicated endoscopic ultrasound (EUS) at Massachusetts General Hospital and Brigham and Women’s Hospital. Thirteen patients had no documented liver disease. Of the 47 with liver disease, 32 had MASLD. Twenty-three patients had cirrhosis, including 14 with compensated and 9 with decompensated disease (Supplementary Table 1). Portal venous blood was obtained via EUS-guided portal venous sampling as previously described^7^. The study was approved under institutional review board protocols 2024P001915 and 2018P000064. Informed consent was obtained from all patients.

All 67 samples were analyzed by HS-GC-MS and measured at least twice on different days using a commercial ADH-based kit (BioAssay Systems, ECET-100). Deuterated ethanol served as the HS-GC-MS internal standard as previously described^8,9^ .An independent laboratory at Oregon Health & Science University analyzed a randomly selected subset of 35 plasma samples by GC-FID, blinded to sample identity and to the enzymatic and HS-GC-MS results. Both chromatographic methods included ethanol-spiked plasma controls.

The enzymatic assay gave an ethanol-equivalent signal in all 67 samples with the highest readings reaching several millimolar (Figure 1A), broadly consistent with previous reports in portal blood samples^4^. However, HS-GC-MS detected no ethanol above the limit of detection in any sample, including those with the highest enzymatic signal (Figure 1B). Independent GC-FID measurements in 35 randomly selected samples also did not identify millimolar ethanol-equivalent concentrations inferred from the ADH-based assay. One sample yielded a signal above the GC-FID detection limit but below the quantifiable range (Figure 1C). Both chromatographic methods accurately detected and measured positive controls. To assess enzymatic assay stability in the context of freeze-thaw cycles and possible ethanol evaporation, a subset of nine samples were measured four times over eight months with intervening freeze-thaw cycles with no change in signal (Supplementary Figure 1).

**Figure 1.**
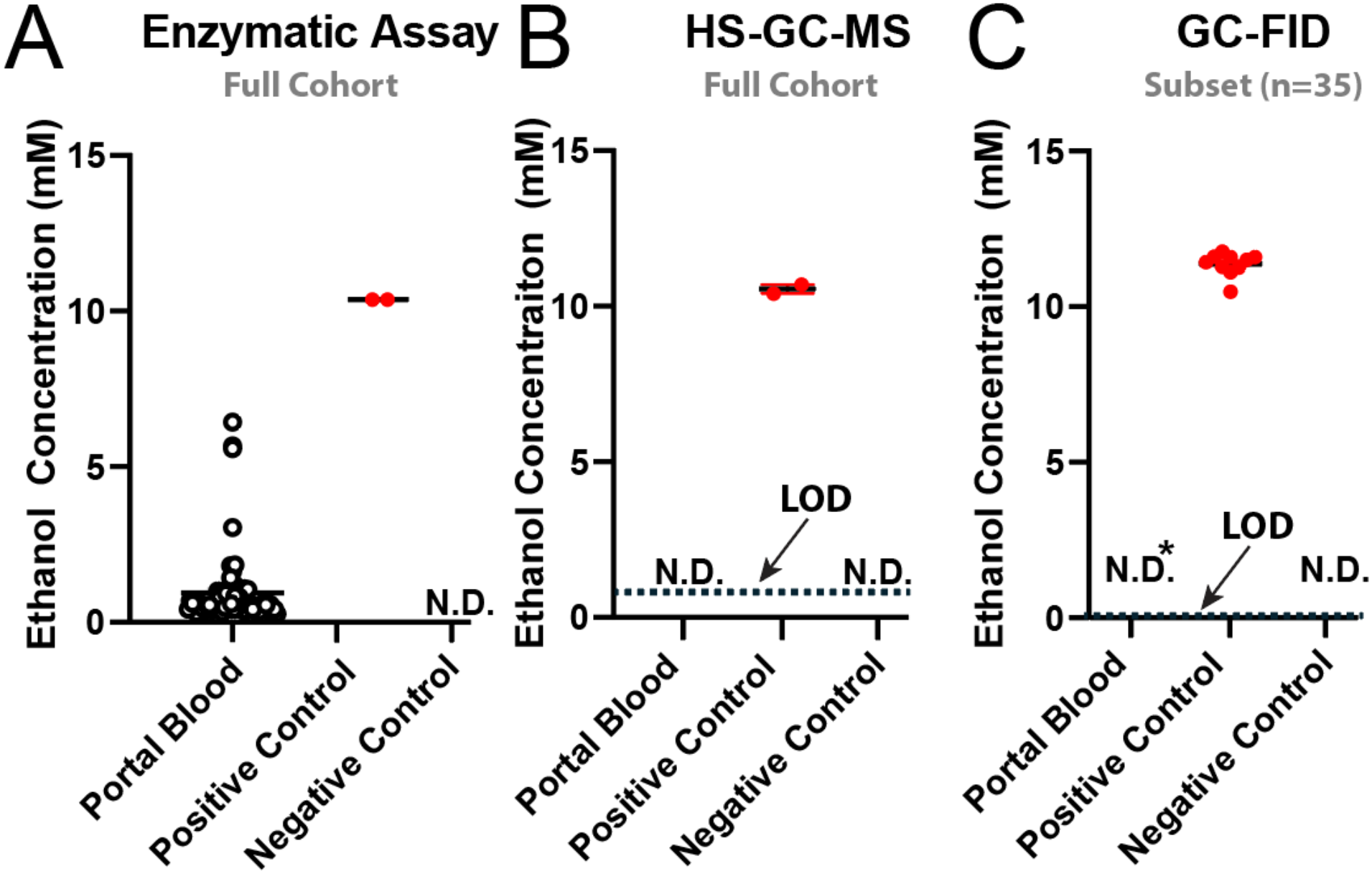
Discordance between enzymatic and chromatographic measurements of ethanol in human portal venous blood. (A) ADH-based enzymatic assay measurements in the full (B) Headspace gas chromatography-mass spectrometry (HS-GC-MS) measurements in the full cohort (n=67). (C) Gas chromatography-flame ionization detection (GC-FID) measurements in a subset of samples (n=35). Positive controls contained ethanol at a nominal concentration of 10 mM. Dashed horizontal lines indicate the assay-specific limits of detection (LOD). N.D., not detected above the LOD (0.7 mM for GC-MS, 60 μM for GC-FID). Panel A reports ethanol-equivalent concentrations calculated from the enzymatic signal. *One GC-FID sample generated an ethanol signal above the estimated LOD but was too low to quantify.

As neither chromatographic method detected quantifiable ethanol in the portal venous blood, including samples from patients with MASLD, these findings suggest that the findings of high portal ethanol concentrations previously reported in MASLD^4^ are not broadly generalizable and that substantial exposure to gut-derived ethanol may not be a common contributor to MASLD pathogenesis. We note that endogenous ethanol may still be present below our detection limit, but at concentrations well below those reported in previous studies

Enzymatic assays nevertheless reported apparent ethanol concentrations in the millimolar range in some samples, in discordance the highly specific chromatographic methods simultaneously employed. This demonstrate that enzymatic assays can substantially overestimate portal ethanol concentrations, most plausibly through oxidation of non-ethanol substrates. As such, we suggest all assessments of EEP in blood should rely on chromatographic, not enzymatic, measurements of ethanol.

## Data Availability

All data produced in the present study are available upon reasonable request to the authors

## ACKNOWLEDGEMENTS

We thank Tim Carslon, Steven Gonzales, and Rupak Khadka for their assistance in obtaining GC-FID measurements at the Oregon National Primate Research Center at OHSU.

## Supplementary Methods

For the HS-GC-MS and GC-FID assays, the limit of detection was estimated from each standard curve as 3.3 times the standard deviation of the response divided by the slope. In a subset of 9 samples, the assay was repeated on four separate days over eight months, with intervening freeze-thaw cycles, to assess stability of the ADH-reactive signal. One assay run was excluded from quantitative ethanol-equivalent concentration calculations because of an anomalous calibration curve which would have resulted in higher apparent ethanol-equivalent concentrations. Raw sample absorbance measurements from all four runs were retained to assess persistence of the ADH-reactive signal during prolonged storage and repeated freeze–thaw cycles (Supplementary Figure 1).

**Supplementary Table 1.**
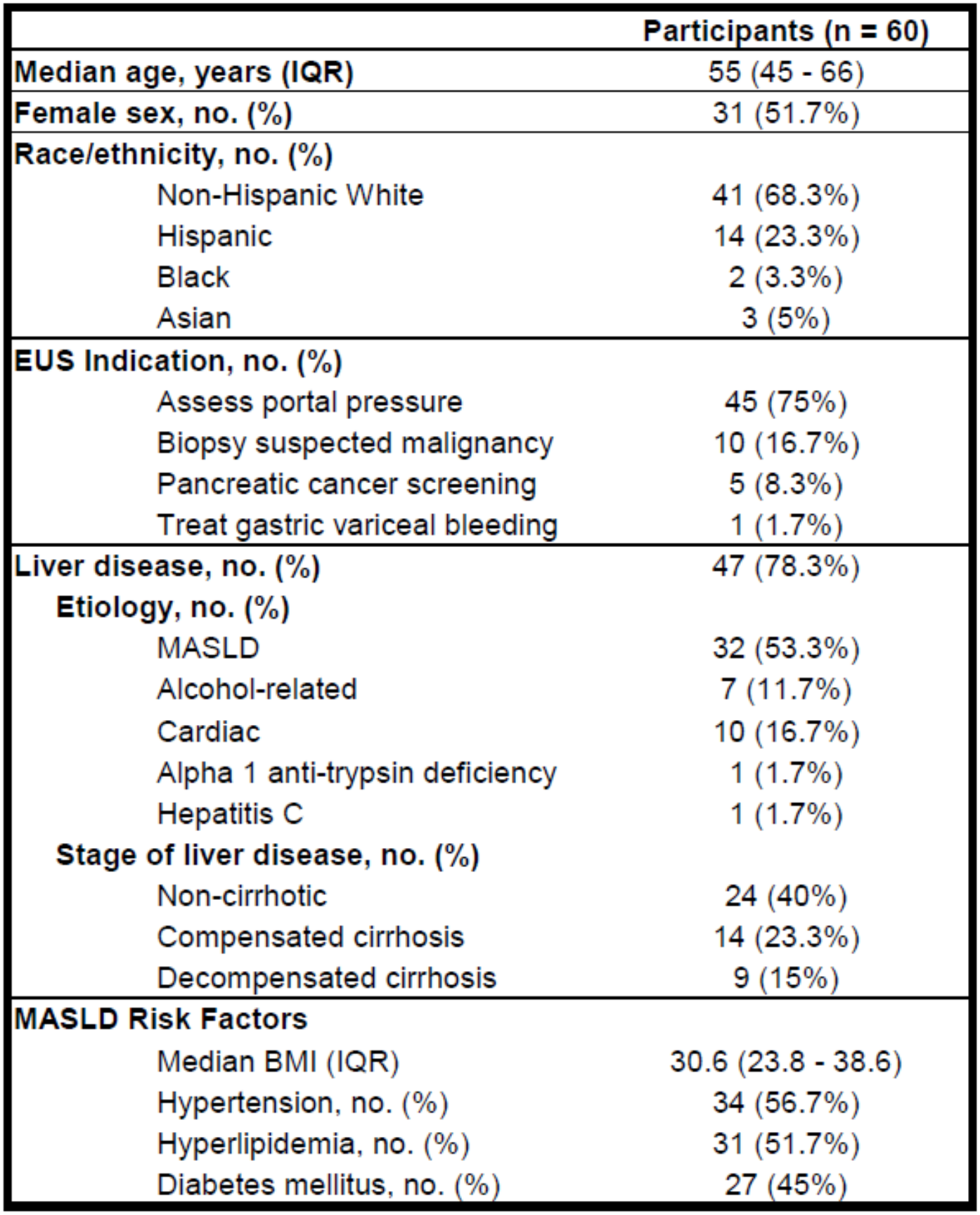
Patient Demographics.

|  | **Participants (n = 60)** |
|---|---|
| **Median age, years (IQR)** | 55 (45 - 66) |
| **Female sex, no. (%)** | 31 (51.7%) |
| **Race/ethnicity, no. (%)** |  |
| Non-Hispanic White | 41 (68.3%) |
| Hispanic | 14 (23.3%) |
| Black | 2 (3.3%) |
| Asian | 3 (5%) |
| **EUS Indication, no. (%)** |  |
| Assess portal pressure | 45 (75%) |
| Biopsy suspected malignancy | 10 (16.7%) |
| Pancreatic cancer screening | 5 (8.3%) |
| Treat gastric variceal bleeding | 1 (1.7%) |
| **Liver disease, no. (%)** | 47 (78.3%) |
| **Etiology, no. (%)** |  |
| MASLD | 32 (53.3%) |
| Alcohol-related | 7 (11.7%) |
| Cardiac | 10 (16.7%) |
| Alpha 1 anti-trypsin deficiency | 1 (1.7%) |
| Hepatitis C | 1 (1.7%) |
| **Stage of liver disease, no. (%)** |  |
| Non-cirrhotic | 24 (40%) |
| Compensated cirrhosis | 14 (23.3%) |
| Decompensated cirrhosis | 9 (15%) |
| **MASLD Risk Factors** |  |
| Median BMI (IQR) | 30.6 (23.8 - 38.6) |
| Hypertension, no. (%) | 34 (56.7%) |
| Hyperlipidemia, no. (%) | 31 (51.7%) |
| Diabetes mellitus, no. (%) | 27 (45%) |

**Supplementary Figure 1.**
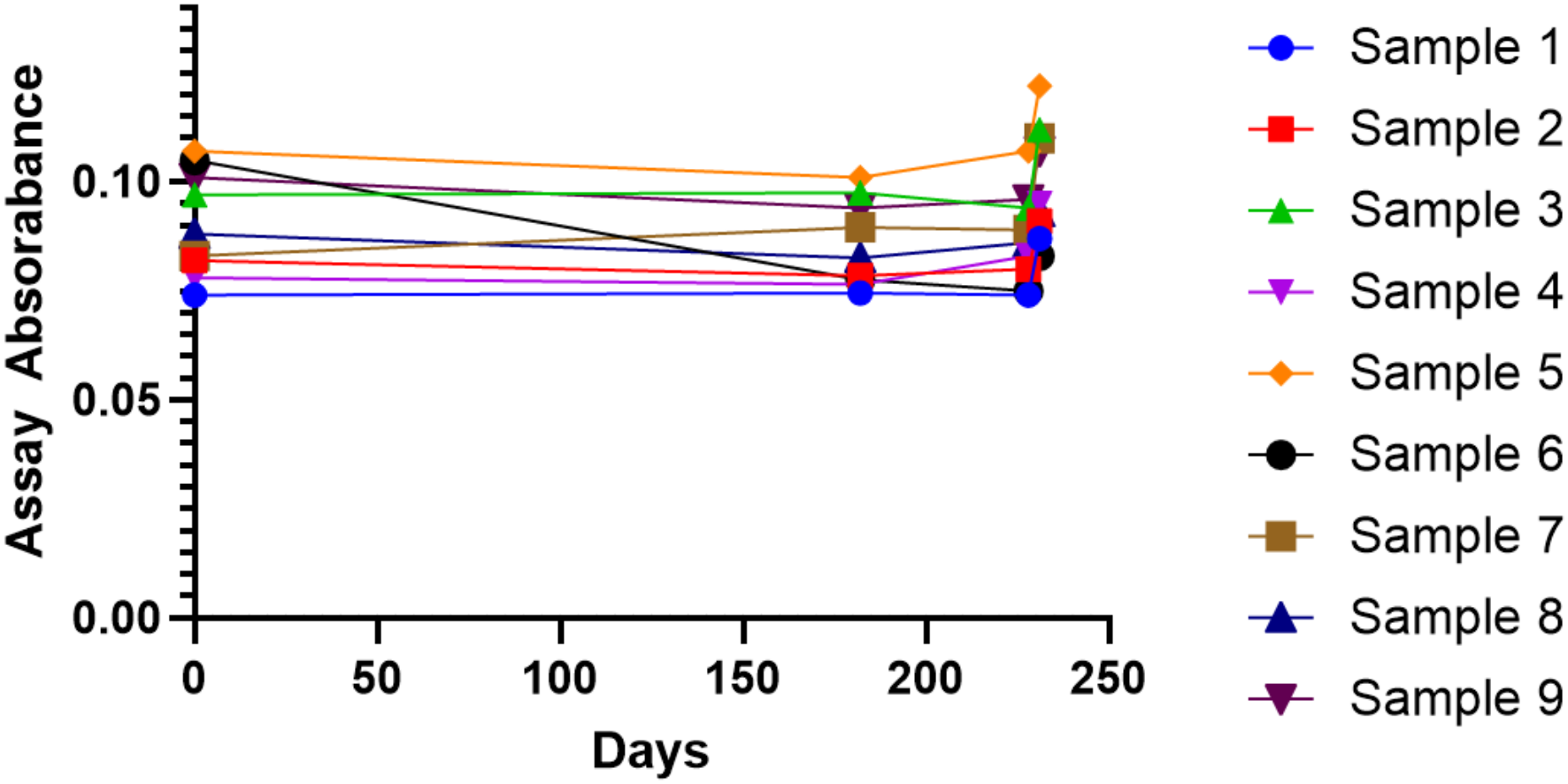
Stability of ADH-based enzymatic assay signal following repeated freeze–thaw cycles. Nine portal venous plasma samples were analyzed using an ADH-based enzymatic ethanol assay on four separate occasions over 231 days, with intervening freeze–thaw cycles. Absorbance values are shown, with individual samples represented by different colors and connected across measurements.

